# Shared normative brain morphometry across the psychosis spectrum and unaffected first-degree relatives

**DOI:** 10.64898/2026.12.10.26370036

**Authors:** Alessia Pasquini, Chloé Gomez, Patricia Segura, Natalia García-San-Martín, Claudio Alemán-Morillo, Pablo Salguero Quirós, Lena Dorfschmidt, John Suckling, Richard A. I. Bethlehem, Benedicto Crespo-Facorro, the Lifespan Brain Chart Consortium, Rafael Romero García

## Abstract

**Background and Hypothesis:** Schizophrenia (SCZ), schizoaffective disorder (SAD) and bipolar disorder (BD) have substantially overlapping genetic architecture and neurobiological substrates, yet their structural overlap has not been mapped on a common scale. Brain abnormalities have been found in relatives as well, although the extent and overlap across relative groups have seldom been investigated within a psychosis-spectrum scaffolding.

**Study Design:** SCZ, SAD, BD, and their relatives were charted using the population modeling framework on cortical thickness (CT), gray matter volume (GMV), surface area (SA) and subcortical gray matter volume in 1,561 individuals across 14 sites to investigate shared brain morphometry across clinical individuals and unaffected relatives.

**Study Results:** Each disorder showed lower centile scores than controls, with the largest differences in SCZ and more moderate decreases in SAD and BD. The three maps were positively correlated, and this result held against spatial autocorrelation models (spin test). Brain patterns were not modulated by interactions between diagnosis and sex/age in either case-control or cross-diagnostic analyses. When comparing clinical individuals vs their unaffected relatives, SA and GMV showed the strongest similarity between the two groups, with relatives expressing between 30% and 70% of the patient-level deviation from controls in each region. Moreover, relatives of one disorder resembled the clinical maps of the other two disorder groups, indicating common structural differences in relatives as well.

**Conclusions:** This evidence shows a brain morphometric pattern spanning from the psychosis spectrum to their unaffected relatives, and highlights the value of population modeling for studying shared neurobiology across diagnoses.

## Introduction

Schizophrenia (SCZ), schizoaffective disorder (SAD) and bipolar disorder (BD) are generally thought of as part of the psychosis spectrum ^1^, given the symptom overlap ^2^, cognitive dysfunctions ^3^ and shared genetic liability ^4,5^. Structural MRI findings also point to a degree of neuroanatomical overlap. Large ENIGMA studies have found shared cortical abnormalities in SCZ and BD ^6–8^, with BD showing a more limited pattern of abnormalities rather than a completely distinct neuroanatomical profile. A key challenge is that the brain changes are often influenced by age, sex and head size. Previous studies have demonstrated that sex differences are present in many brain regions and that age effects are widespread throughout the brain ^9^. Population modeling is used in psychiatric comparisons ^10^ to account for the effects of these confounding variables. BrainCharts, analogous to pediatric growth charts, re-express each individual’s brain regions as a centile score relative to a sex- and age-matched cohort ^11,12^. Population curves were derived from over 100,000 typically developing individuals, and the same cohort has shown high reliability and stable, unbiased estimates with sample sizes of over 80-100 individuals ^11^. This approach has proven valuable in recent applications: centile deviations of individuals within the psychosis spectrum and their first-degree relatives map onto cortical microarchitecture ^13,14^, and such deviations are also apparent in drug-naive first-episode psychosis ^15^. The effect sizes of the regional centiles also correlated with vulnerability in different psychosis-related groups ^16^. Large cross-disorder studies have also identified shared genetic factors between SCZ and BD ^4,17^.

Familial liability may be linked to shared brain abnormalities, with relatives exhibiting a brain pattern similar to that of individuals with a clinical diagnosis. Meta-analytical evidence shows that relatives of individuals with SCZ and BD have thalamocortical reductions ^18^. Other structural MRI findings support the idea that some of the brain differences found in relatives are disorder-specific, while some are shared across the psychosis spectrum. Zhang et al. 2020 ^19^ found reduced right cerebellar volume in SCZ and BD relatives, whereas thalamic reductions were specifically linked to SCZ risk and frontal abnormalities to BD risk. ENIGMA data suggest different neurodevelopmental trajectories for the two conditions in early life, with SCZ relatives showing abnormal thalamus and global brain measures and BD relatives showing increased intracranial volume ^20^. This suggests that relatives do show brain abnormalities when compared to controls and that such abnormalities are at least partly associated with a general psychosis-spectrum vulnerability, although some of the abnormalities appear to be disorder-specific ^21,22^. It remains important to determine the degree to which relatives express common cross-diagnostic brain alterations and distinct familial patterns.

In this study, we chart individuals with SCZ, SAD and BD on cortical and subcortical centiles to test whether sex and age modulate morphometric differences. We used both linear and non-linear methods, including a sliding-window analysis, to assess any interaction between diagnosis and age/sex. We also examined cross-diagnostic topographic correlations within the three clinical groups, with their relatives, and finally a cross-relative comparison.

## Methods

### Sample and datasets

T1-weighted images were obtained from 14 sites across five datasets: the Bipolar-Schizophrenia Network on Intermediate Phenotypes (BSNIP) ^23^, the Iowa Longitudinal Study ^24^, the Psychosis and Affective Research Domains and Intermediate Phenotypes (PARDIP) bipolar study ^25^, OpenNeuro Dataset ds000030 ^26^, and the Mind Clinical Imaging Consortium (MCIC) ^27^. The final sample included images from 1,561 individuals (mean age 31.8 ± 9.6 years, range 18-50): 481 controls (207 female); 415 with SCZ (176 female); 66 with SAD (36 female); and 189 with BD (112 female), 410 non-psychotic first-degree relatives (222 of SCZ patients, 74 of SAD patients, 114 of BD patients) were included. Individuals in the clinical groups had a confirmed diagnosis based on DSM-IV criteria. Inclusion criteria for the final sample were: (1) clinical groups of at least 10 individuals; (2) studies and/or sites with full centile information for both regional and hemispheric scores; (3) sites with at least one control and one clinical individual; and (4) restricting age inclusion to 18-50 years. Each diagnosis was analyzed separately against sex- and site-matched controls. For details of each dataset, demographics before and after quality control, and group differences, see Supplementary Materials (Dataset description, Tables S1–S5). Data on comorbid conditions and gender identity were not available. Each primary study obtained ethical approval and informed consent when collecting data from the participants; the Ethical Research Committee of the University of Seville granted further approval (no. 2024-2534) for this secondary analysis.

### Data processing

T1-weighted images were acquired across several sites. All scans were processed with FreeSurfer version 6.0.1 (https://surfer.nmr.mgh.harvard.edu/), and regional and subcortical estimates were extracted using the Desikan-Killiany atlas ^28^ and the automatic subcortical segmentation by FreeSurfer, with a final result of 34 cortical and 7 subcortical regions per hemisphere. More information about the regions extracted and employed in the following analyses can be found in Table S6. Centile scores were derived from the lifespan BrainCharts GAMLSS-based population models ^11,12^, which account for age, sex, and study effects and were developed from over 100,000 typically developing individuals. Centile scores range from 0 to 1, with 0.5 representing the population median, or the value that divides the data for a specific sex- and age-matched cohort in half. Scores were obtained for cortical thickness (CT), gray matter volume (GMV), and surface area (SA) for hemispheric and cortical regions, as well as subcortical volumes at the hemispheric and regional level.

### Statistical analyses

#### Group differences

Group differences by diagnosis in centile scores were assessed by linear regression including z-scored age, sex, site, and diagnosis-by-age and diagnosis-by-sex interactions as covariates, applied to regional and hemispheric scores separately for each diagnosis:

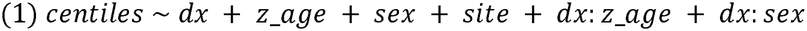

The Benjamini-Hochberg FDR procedure was applied to control for multiple comparisons. The initial analyses focused on case-control differences, and each diagnosis was modeled separately. Regressions were run on a sex- and site-matched control subset, given the smaller size of some clinical groups. To assess residual site effect, a linear mixed model was used, with fixed effects dx, z-scored age, sex, and the interactions between diagnosis and age/sex, and site as a random effect. Since the random effect was not significant, the linear model was preferred.

To test whether regional effects were independent of global effects, we subtracted each participant’s mean hemispheric centile from each regional centile score and re-ran the linear regression models.

#### Sex differences

The primary test to investigate sex differences was a diagnosis-by-sex interaction. As a complementary analysis, sex-stratified models were also fitted, estimating case-control differences separately in males and females, and the resulting sex-specific effect-size maps were compared. Topographic similarity was quantified with Spearman correlations and evaluated against spin (cortical) or shuffle (subcortical) tests. The spin test assesses the correlation between two cortical maps against a null distribution generated by randomly rotating one map’s spherical projection, thereby preserving spatial autocorrelation ^29^. For subcortical structures, where no spherical projection exists, the subcortical region labels were randomly permuted (shuffle test) using the shuffle function from the ENIGMA toolbox ^30^.

The spin test allowed us to determine which maps were correlating and which ones could potentially be independent. To assess whether male and female case-control maps differed beyond sampling variability, a permutation analysis was employed based on the combined sum of squared error (SSE). A high SSE meant the two maps were highly different from each other, providing complementary information to the correlation (or similarity) of the male-female brain maps. For the permutation, sex labels were randomly reassigned 1,000 times, and the sex-stratified models were run again. For each permutation, the SSE of the two models was recomputed, creating a null distribution which was used to compare against the observed SSE. P-values were calculated as the proportion of SSE in the null distribution being larger than the observed SSE, indicating whether the two observed maps are more different than expected by chance.

#### Age effects

Age modulation of the case-control effect was tested in two ways. First, as the diagnosis-by-age interaction in the main linear model. Then, with a sliding window analysis. For the latter, participants were grouped into 10-year windows starting at 18-27 years and advancing by one year up to 41-50 years. Within each window, the linear model was fitted on a random subsample matched to the smallest group size across diagnoses for any age bin and bootstrapped 1,000 times. The mean Cohen’s *d* across bootstraps was taken as the effect estimate for that window. The analysis was run separately for each diagnosis and for sex-stratified subgroups. The window with the largest Cohen’s *d* was defined as the age of peak effect. To test whether this peak was different from chance, participant ages were randomly shuffled 1,000 times, and the same procedure was repeated, generating a null distribution against which the observed peak was compared.

#### Cross-diagnostic similarities

A diagnostic effect map (region-wise Cohen’s *d*) was computed for each disorder from the case-control analyses. Cross-disorder topographic similarity was assessed by correlating these maps and testing each correlation against spin/shuffle spatial nulls with an FDR correction applied across all the pairs.

#### Effects in unaffected relatives

Only the BSNIP dataset was used for these analyses, as it was the only study with available data on relatives. For each clinical individual, there was only one relative, so no family was overrepresented. Analogously to the estimation of the previous clinical-versus-control model, relative-versus-control and clinical-versus-relatives Cohen’s *d* maps were calculated after adjusting for z-scored age, sex, and site, and FDR-corrected. The clinical-versus-control and relative-versus-control maps were correlated with Spearman ρ to assess whether regional vulnerability is shared between groups. Significance was evaluated against a spin test for cortical features and a permutation shuffle test for subcortical ones. An FDR correction was applied across the twelve diagnosis-by-measure pairs. The OLS slope β of the relative map regressed on the clinical map was computed as:

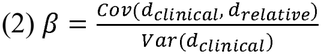

β captures the magnitude of the relative effect expressed as a proportion of the patient effect. A slope of β = 1 would indicate that relatives and clinical individuals show the same severity in centile score decreases, while β = 0 would indicate that relatives’ and patients’ maps are independent of each other. Intermediate values (0 < β < 1) indicate that the brain patterns of relatives and clinical individuals are similar, although the severity of difference in centile scores compared to controls is more moderate in relatives compared to the clinical group.

To determine whether the neuroanatomical profile of relatives was diagnosis-specific or shared across the psychosis spectrum, the relatives’ map of one group was compared to the patients’ map of every other diagnostic group with a Spearman correlation ρ, and evaluated against spin and shuffle nulls with FDR correction. High off-diagonal correlations indicate a pattern shared across disorders.

## Results

### Hemispheric differences

At the hemispheric level, individuals with SCZ showed consistent reductions compared to controls on every measure and in both hemispheres (Cohen’s *d* for the left and right hemispheres, respectively: CT-0.28 and-0.26, GMV-0.24 and-0.24, SA both-0.15, and subcortical volume-0.14 and-0.13; at FDR *q* < 0.001). SAD showed similar bilateral reductions across all four measures (CT-0.17 and-0.12, GMV-0.23 and-0.22, SA-0.19 and-0.18 and subcortical volume-0.14 and-0.15), each surviving correction (q < 0.05). The BD group showed no significant hemispheric effect (Figure S1).

### Regional differences

Reductions were also observed at the regional level (Figure 1). The SCZ group was characterized by lower centile scores in 62 out of 68 cortical regions for CT (*d* =-0.07 to - 0.26), all 68 for GMV (*d* =-0.07 to-0.24), 54 of 68 for SA (*d* =-0.07 to-0.17), and 8 of 14 subcortical structures (d up to-0.21); peak effects reached *d* =-0.17 to-0.26 at *q <* 0.001 in left lateral orbitofrontal CT, left superior frontal GMV/SA, and left hippocampus. SAD showed a similar but less widespread pattern, with GMV most affected (30 of 68 regions, peak right middle temporal *d* =-0.30, *q* < 0.001), followed by SA (9 of 68), subcortical volume (5 of 14) and CT (3 of 68), concentrated in the temporo-occipital area and limbic cortex. BD showed focal effects, with GMV reaching significance in 15 regions (peak right lateral occipital *d* =-0.26, *q < 0.0*01) in the occipital and limbic cortex, CT and SA each in only four regions, while no subcortical structure survived correction.

**Figure 1.**
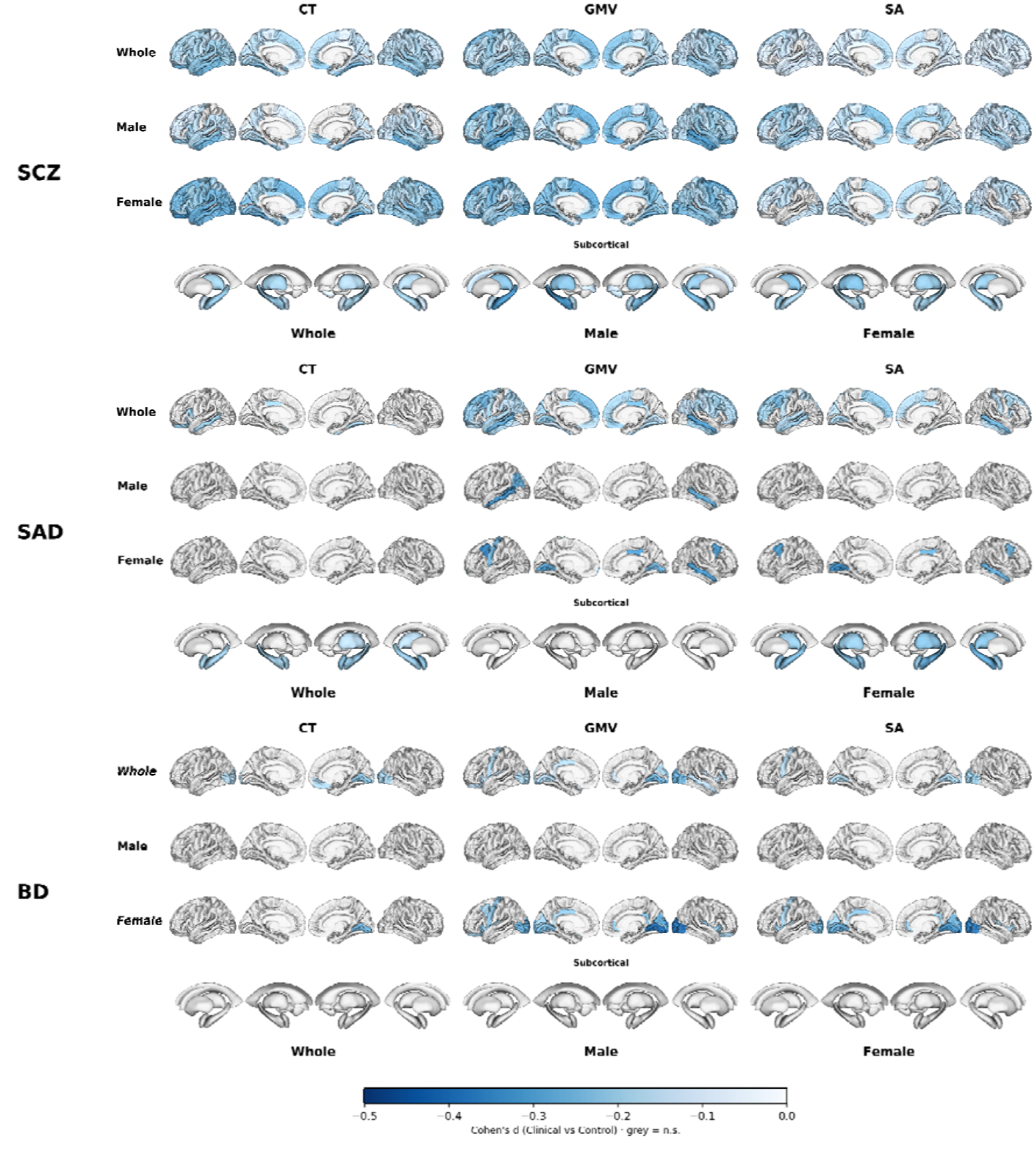
Brain maps (DK atlas, 68 cortical regions, 14 subcortical) of case-control differences in cortical and subcortical centile scores for SCZ (n = 415; 239 males, 176 females), SAD (n = 66; 30 males, 36 females) and BD (n = 189; 77 males, 112 females), each versus controls. Maps show Cohen’s d for CT, GMV and SA, and for subcortical volume, in the whole sample and, separately, in males and females. FDR-significant regions (q < 0.05) are colored and non-significant regions gray; blue denotes lower centiles than controls.

No evidence of sex modulation was found: the diagnosis-by-sex interaction was non-significant after FDR correction in all three disorders. In sex-stratified analyses, male and female maps were significantly correlated in SCZ (Spearman ρ = 0.39-0.77 across measures, all *p-spin* ≤ 0.001), with weaker but positive concordance in the smaller SAD and BD groups reaching significance only for SAD subcortical volume (ρ = 0.67, *p-shuffle* = 0.003) and BD GMV (ρ = 0.26, *p-spin* = 0.022). No observed male–female map differences, as computed by the SSE, were significant against the permutation null after FDR correction, indicating limited evidence for sex-related differences (Figure S2).

The main effect of age was limited, consistent with centiles being age-normed. After FDR correction, in the SCZ group, 17 of 68 regions were significant for CT, and 7 of 14 for subcortical regions. In the SAD group, 7 regions were significant for CT and another 7 for subcortical volume, while BD did not show any significant main effect of age. The diagnosis-by-age interaction was not significant in any of the three disorders, except for left superior parietal GMV in SCZ.

The sliding-window analysis for hemispheric scores (Figure 2) showed that CT and GMV deficits peaked between 35 and 40 years in both SCZ (mean age: CT = 36.5 years, GMV = 36.5 years) and SAD (CT = 36.5 years, GMV = 38.1 years). In SCZ, SA and subcortical volume showed weaker effect sizes overall (mean Cohen’s *d* =-0.40 and-0.28, respectively, versus-0.56 for CT); SA peaks were distributed later across regions (mean 43 years) rather than showing uniformly smaller variation. In SAD, SA peaked in a similar window to CT and GMV (mean window age 38.5 years), while subcortical peaks were more variable. Effects in BD were milder across all measures and did not converge on a clear age peak. Figure S3 provides regional detail on age-of-peak estimates; no regional finding survived permutation and FDR correction, so results are descriptive. For SCZ, CT and GMV peaks clustered in orbitofrontal, inferior temporal, and insular cortex around the windows with mean age 30-36 years, with fusiform showing the strongest peak *d* =-0.99, while SA peaked later (around 44-46 years), with the strongest effects in posterior parietal regions. SAD peaks were concentrated in the 35-40 year windows for both GMV and SA (frontal, cingulate, temporal regions), with CT more variable (41/68 regions peaked in the 30-40 year windows, while the rest showed peaks before the age of 30) and subcortical peaks predominantly late (10/14 regions ≥ 40 years; mean window age = 41.0 years). BD showed a similar later CT pattern (6 regions peaked before 30 years of age), while SA peaked earlier in life (24 regions peaked before 30 years).

**Figure 2.**
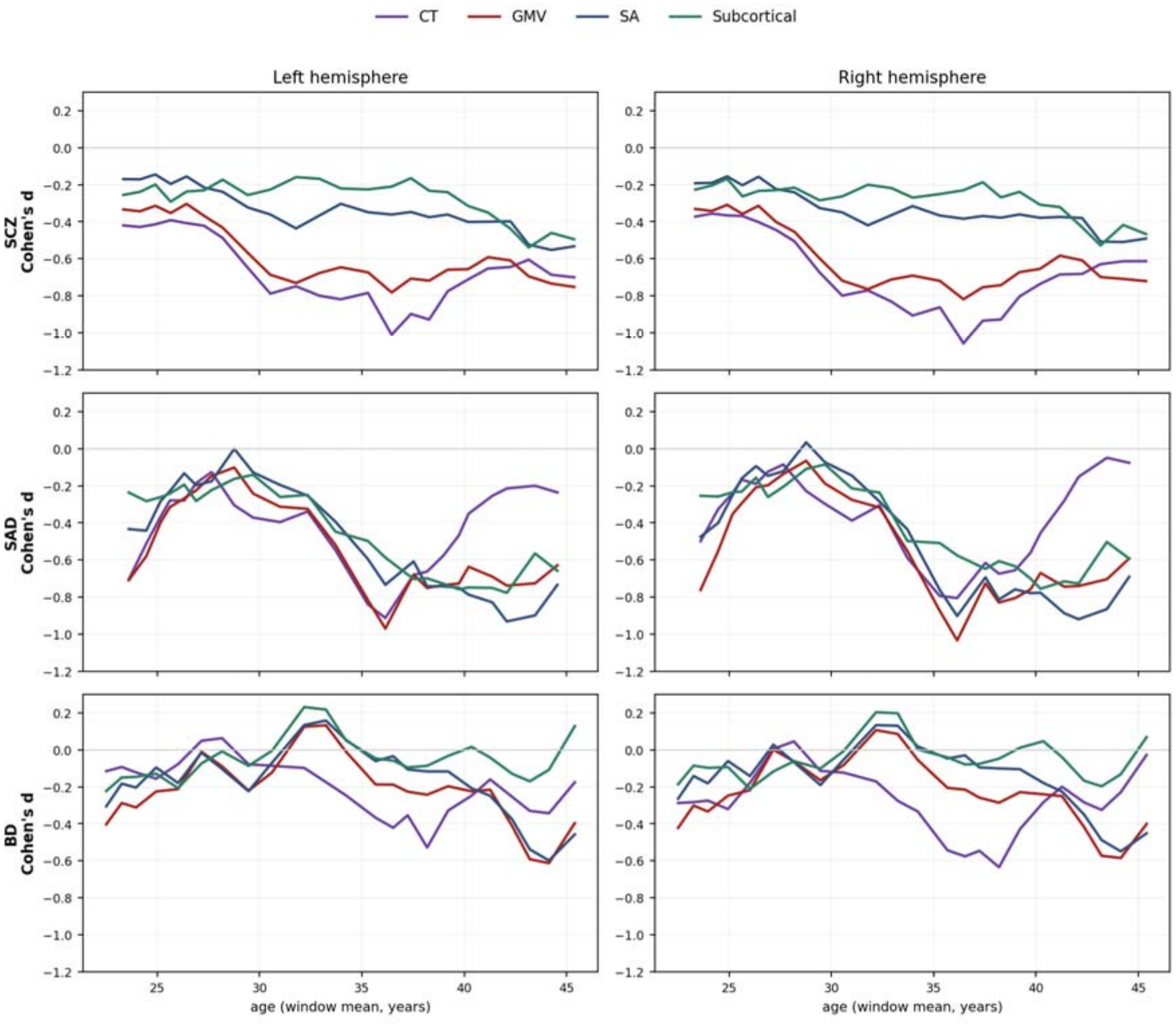
Sliding-window analysis of the case-control effect across ages 18 to 50 years. For each diagnosis (rows) and hemisphere (columns), the hemispheric case-control average Cohen’s *d* for CT, GMV, SA and subcortical volume is plotted across overlapping 10-year age windows.

As a sensitivity analysis, each region was normalized as the difference between the regional score and hemisphere mean, and models were refitted (Figure S4). For cortical measures, effects were generally less widespread, with SCZ showing significant effects for CT in 12 regions, for GMV only the left superior frontal, and for SA in the left superior frontal and right entorhinal regions. No regions were significant in SAD. BD showed few significant regions, mostly in the occipital cortex (lateral occipital and lingual cortex for both CT and GMV). For subcortical regions, significant reductions in SCZ were confined to the bilateral hippocampus, bilateral thalamus, and left amygdala. No subcortical region survived FDR correction in SAD or BD after normalization.

### Shared structural patterns across disorders

The three disorders shared a common cortical and subcortical topography. Every pairwise case-control map correlation was positive and survived spin/shuffle testing with FDR. Individuals with SCZ and SAD showed moderate to strong correlations (Figure 3; Spearman ρ = 0.58-0.77); BD also showed similarity with both SCZ (ρ = 0.40-0.81) and SAD (ρ = 0.24-0.56). Subcortical maps showed the strongest correlations across all three disorders.

**Figure 3.**
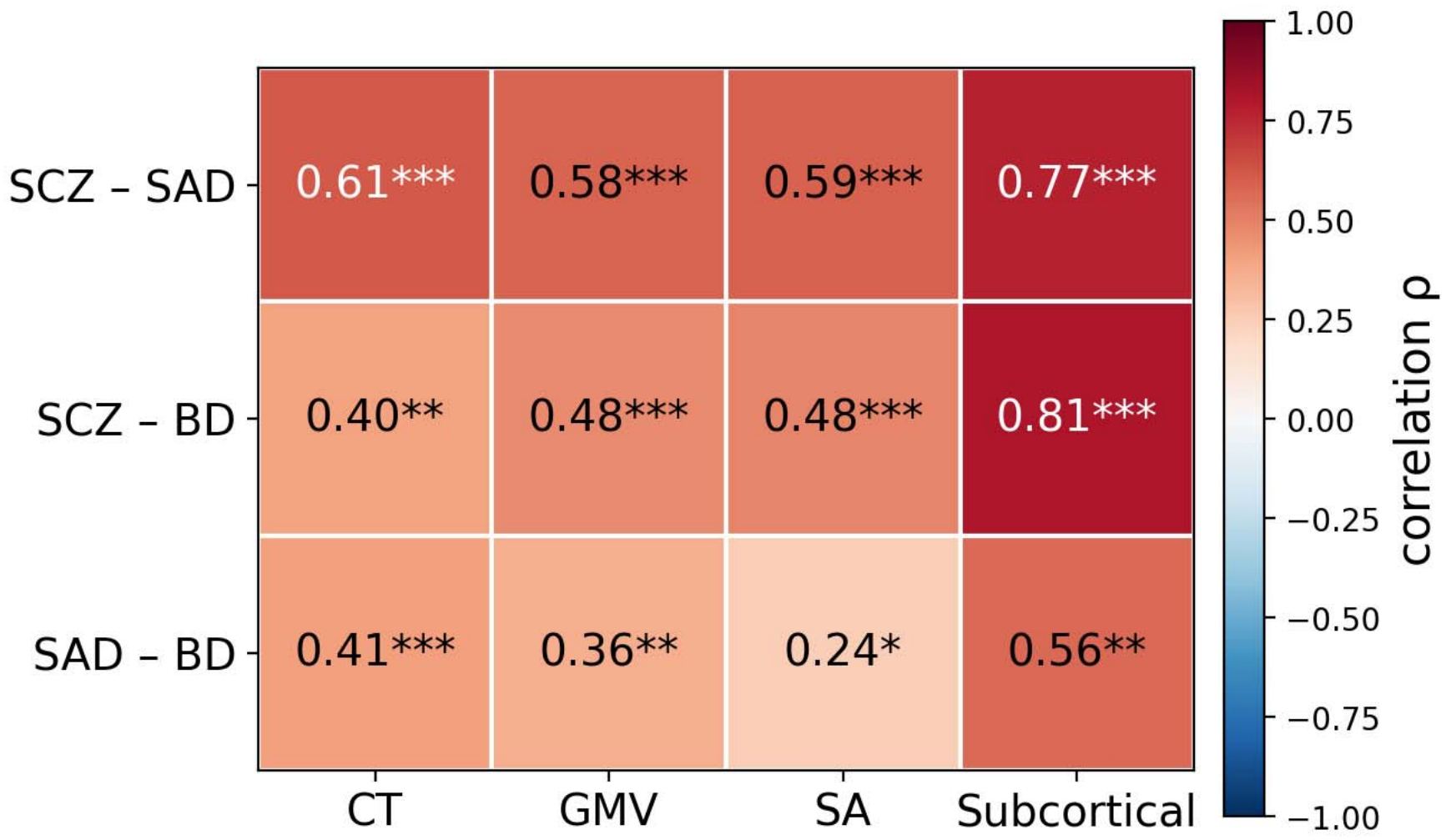
Shared case-control topography across the psychosis spectrum. Each cell is the Spearman correlation between two disorders’ case-versus-control effect maps, computed per measure; asterisks denote the FDR-corrected significance (*q < 0.05, **q < 0.01, ***q < 0.001). 68 DK regions for cortical measures and 14 FreeSurfer-segmented regions for subcortical scores were analyzed.

### Structural patterns in unaffected relatives

Applying the same regression model used to evaluate case-control differences, the SCZ relatives showed significant deviations from controls in SA in 15 of 68 regions (*d* =-0.12 to - 0.18), clustered in occipital and temporal cortex and extending to the superior frontal cortex and the frontal pole (Figure S5). SCZ relatives showed a single CT region with significant deviation (left transverse temporal, *d* = 0.17). SAD relatives reached significance in no region on any measure, and BD relatives in a single region with CT deviation (left postcentral, *d* = 0.19).

Compared with clinical cases, SCZ relatives showed significantly greater CT across 54 of 68 cortical regions (FDR *q* < 0.05; mean *d* = 0.32), with the largest effects concentrated in temporal and frontal regions: transverse temporal cortex (*d* = 0.63), pars opercularis (*d* = 0.52), middle and superior temporal gyri (*d* = 0.45-0.49), insula (*d* = 0.49), and lateral orbitofrontal cortex (*d* = 0.41). Relatives showed increased GMV centiles in 24 of 68 regions (mean *d* = 0.29), with the strongest effects again in transverse temporal cortex, superior temporal gyrus, middle temporal gyrus, parahippocampal gyrus, and insula. SA did not survive FDR correction in any group. SCZ relatives showed greater hippocampal (*d* = 0.35 bilaterally) and amygdalar volume (*d* = 0.27-0.32) than clinical cases, while the pallidum (bilateral; *d* =-0.26 to -0.32) and left caudate (*d* =-0.23) were decreased compared to patients, suggesting differential sensitivity of limbic versus striatal structures to illness-specific processes. Effects in SAD and BD relatives were focal. Only a single CT region survived correction in SAD relatives (left isthmus cingulate; *d* = 0.57), and six frontal and parietal regions survived in BD relatives (inferior parietal, posterior cingulate, pars opercularis, superior frontal, pars triangularis, rostral middle frontal; mean *d* = 0.39), with no significant GMV, SA, or subcortical effects in either group (Figure 4A).

**Figure 4.**
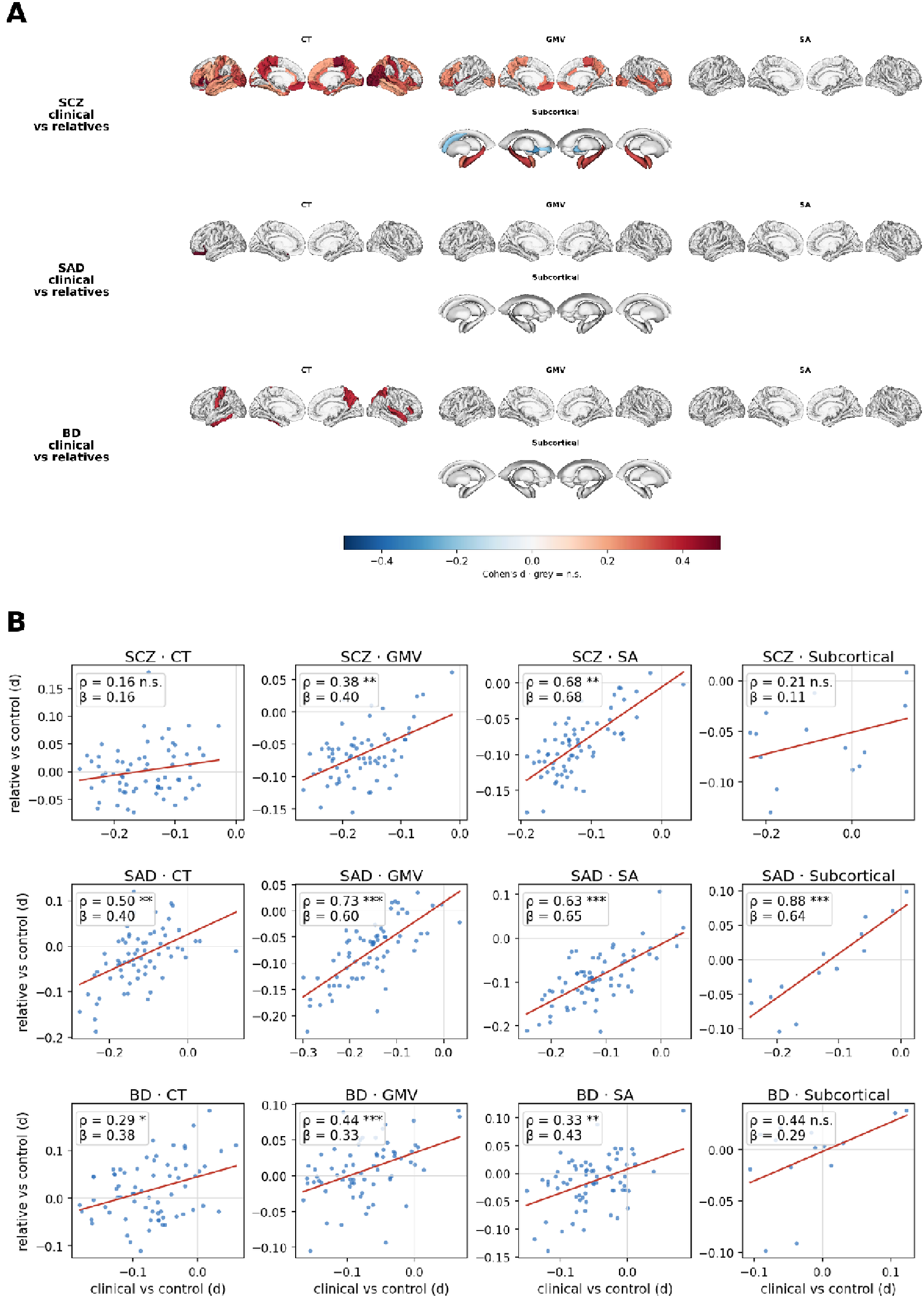
(A) Cortical maps show Cohen’s *d* for the clinical-relative contrast. Only regions surviving FDR correction (*q* < 0.05) are colored; non-significant regions are shown in gray. (B) Regional relationship between the clinical and relative maps. Within each panel (diagnosis × measure), every dot represents a brain region, with its case-versus-control Cohen’s *d* effect on the x-axis and its relative-versus-control *d* effect on the y-axis. The red line is the least-squares fit of the relative on the clinical map; each panel is annotated with the spatial correlation ρ and the slope β. Significance of ρ was assessed under a spin (cortical) or shuffle (subcortical) spatial null, FDR-corrected across the twelve diagnosis-by-measure tests (\**q* < 0.05, \*\**q* < 0.01, \*\*\**q* < 0.001; n.s., not significant). Both analyses included 34 cortical and 7 subcortical regions per hemisphere.

For every diagnosis and measure, the relative-versus-control unthresholded map was correlated with the clinical-versus-control unthresholded map and tested against a spin/shuffle spatial null. Nine of twelve pairs survived FDR correction at *q* < 0.05 (Figure 4B). GMV showed moderate-to-strong correlations across all three diagnoses (SCZ ρ = 0.38, SAD ρ = 0.73, BD ρ = 0.44), as did SA (SCZ ρ = 0.68, SAD ρ = 0.63, BD ρ = 0.33). SAD relatives also correlated strongly with SAD patients for subcortical volume (ρ = 0.80). Only three pairs did not survive correction: SCZ CT (ρ = 0.16, q = 0.07), SCZ subcortical volume (ρ = 0.21, q = 0.10), and BD subcortical volume (ρ = 0.44, q = 0.08). Significant slopes ranged from approximately 0.3 to 0.7, indicating that relatives express between 30% and 70% of the patient-level deviation from controls in each region. For example, if patients with SCZ show a mean centile score reduction of 8 points in a given region relative to controls, their first-degree relatives would show a reduction of roughly 2-6 points in that same region.

### Cross-disorder similarity of relatives’ maps

Most neuroanatomical patterns in relatives overlapped with clinical maps across disorders (Figure 5). SCZ relatives’ spatial maps correlated substantially with BD patient maps across all three cortical measures (ρ > 0.46). Correlations between SCZ relatives and SAD patient maps were weaker and more variable (GMV ρ = 0.34, SA ρ = 0.32). SAD relatives showed moderate correlations with BD clinical maps (GMV ρ = 0.39, SA ρ = 0.43), as well as with SCZ clinical maps (CT ρ = 0.47, GMV ρ = 0.36, SA ρ = 0.29). BD relatives’ cortical maps correlated with SCZ patients’ maps (ρ = 0.33-0.55) and with SAD patients’ maps (ρ = 0.34-0.58), except for SA. At the subcortical level, SAD relatives showed a strong, significant correlation with SCZ clinical maps (ρ = 0.64).

**Figure 5.**
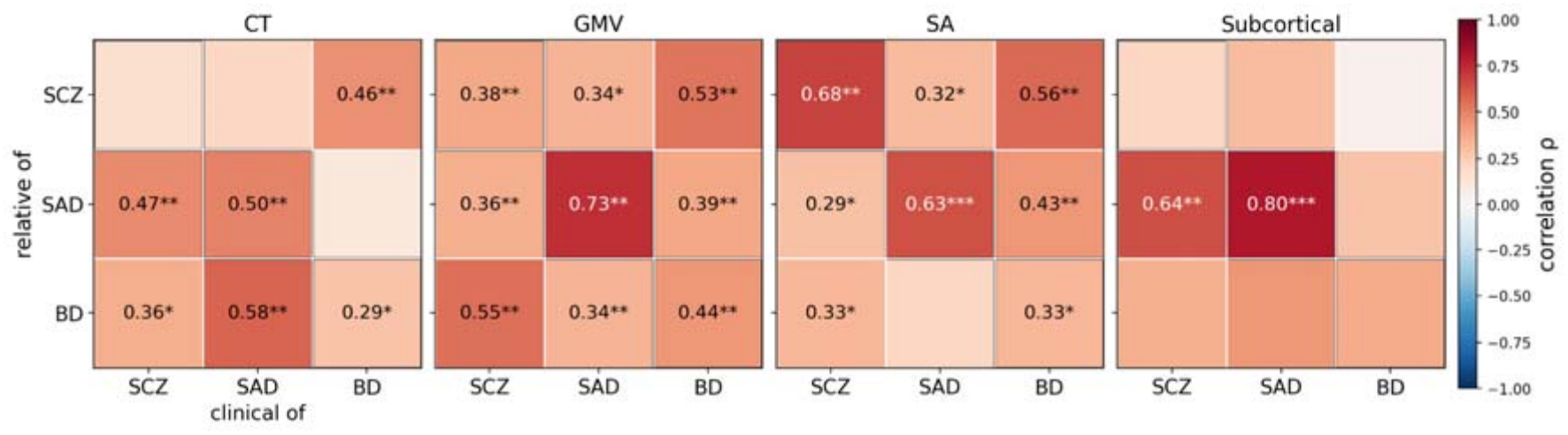
Each cell is the Spearman correlation between the relative-versus-control map of one disorder (rows) and the clinical-versus-control map of each disorder (columns), computed per measure; the diagonal represents within-disorder pairs. Only cells surviving FDR correction are labeled; asterisks denote the FDR-corrected significance (\**q* < 0.05, \*\**q* < 0.01, \*\*\**q* < 0.001).

## Discussion

This study identifies a shared morphometric pattern across SCZ, SAD, and BD, characterized by lower centile scores across CT, GMV, SA, and subcortical volume, with the broadest abnormalities in SCZ, intermediate effects in SAD, and focal changes in BD. This progressive pattern is consistent with prior structural imaging work showing widespread cortical and subcortical abnormalities in SCZ and qualitatively similar but milder changes in BD ^7,8^.

A key contribution is that these similarities were quantified on a population-based scale rather than inferred across separate case-control analyses. The cross-disorder map correlations, especially in subcortical structures, fit with genetic evidence that SCZ and BD share substantial common-variant liability and pleiotropic biological pathways ^31,32^. The intermediate position of SAD also aligns with evidence that psychosis-related genetic loading varies across affective-psychotic subtypes, with SCZ risk alleles showing the strongest loading in SAD bipolar type, followed by BD I and BD II ^33^.

Population modeling and centile-based approaches have now been applied across multiple stages of psychosis, including established SCZ and BD, antipsychotic-naive first-episode psychosis, clinical high-risk states, and SCZ-spectrum longitudinal cohorts ^13,15,34–38^. Across these studies, a consistent finding is that group-level reductions coexist with marked inter-individual heterogeneity, such that only a minority of patients show extreme deviations in the same regions ^38–40^. At the same time, centile deviations are clinically relevant, relating to treatment response, medium- and long-term symptom trajectories, cognition, and functional outcome ^13,37,40–42^. Against this background, our findings extend the centile literature by demonstrating a shared morphometric topography across SCZ, SAD, and BD, and by showing that part of this pattern is also detectable in unaffected first-degree relatives.

The absence of relevant diagnosis-by-sex and diagnosis-by-age interactions suggests that, in centile space, the shared morphometric pattern is largely not influenced by sex and age across adulthood. Studies of the large UK Biobank sample show strong baseline effects of sex, age, and allometry on brain structure^43^, which centile approaches are designed to absorb before estimating case-control contrasts. Still, this conclusion should be interpreted cautiously, because some developmental and familial high-risk studies do report sex-specific morphometric differences, especially earlier in life, suggesting that null adult interactions do not rule out stage-specific effects ^44,45^.

The analysis of unaffected first-degree relatives assessed whether psychosis-spectrum morphometric variation reflects illness expression alone or a broader familial liability. Findings reveal that relatives partially reproduced the clinical brain pattern. Significant slopes ranged between 0.30 and 0.71, indicating that unaffected relatives express roughly one-third to two-thirds of the patients’ morphometric characteristics at the same spatial loci. The relative-vs-clinical contrast showed that unaffected first-degree relatives’ CT and GMV were less affected than patients, even though both groups share some degree of familial liability, indicating that these differences cannot be attributed to familial liability alone but likely reflect illness-related or secondary disease processes, such as illness duration or medication ^18^. More broadly, the more extensive cortical abnormalities observed in SCZ, compared with the weaker or more focal relative effects in SAD and BD, are consistent with prior work suggesting that illness-related structural change is more pronounced in SCZ. By contrast, familial liability may account for a larger share of the morphometric signal in affective psychoses, though direct relative-clinical contrasts alone cannot disentangle genetic, environmental, medication-related, and illness-progression effects ^18^. In SCZ, this interpretation is consistent with studies showing that unaffected relatives often have larger or preserved hippocampal volumes relative to patients, and in some cohorts also less amygdalar reduction, although limbic findings are mixed across studies ^19,46,47^. Consistent with prior basal ganglia studies, SCZ patients show larger pallidal volumes than unaffected relatives, and likely larger caudate volumes as well, although the caudate finding is less consistent across cohorts ^48–51^. This aligns with the endophenotype hypothesis, in which unaffected relatives show state-independent, quantitatively milder neurobiological deviations than their affected counterparts ^52^. Our findings extend the relatives literature by showing that shared brain morphometry is not confined to within-diagnosis relatives, but spans across SCZ, SAD, and BD, supporting a psychosis-spectrum liability map, although an ENIGMA family study suggested disorder-specific developmental effects ^53^.

Prior structural studies in relatives support this interpretation, although the pattern is not uniform across modalities or diagnoses. Meta-analytic work in relatives of SCZ and BD found a shared reduction in thalamic volume, suggesting common thalamocortical vulnerability, but also found disorder-specific involvement of prefrontal, temporal, limbic, and striatal regions ^18^. A transdiagnostic voxel-based morphometry meta-analysis of relatives of individuals with SCZ, BD, and major depression similarly found both overlap and specificity. Across the three groups, relatives showed abnormalities in thalamic, insular, frontal, striatal, and cerebellar regions. However, only right cerebellar GMV alterations were shared across all three disorders. Thalamic and insular abnormalities were more closely linked to SCZ risk, whereas frontal abnormalities were associated with BD risk ^19^. McDonald et al. 2004 ^54^ found that genetic risk for SCZ was associated with fronto-striato-thalamic and temporal gray matter deficits, whereas BD genetic risk was linked more specifically to anterior cingulate and ventral striatal deficits, alongside a generic white-matter reduction common to both disorders. Another family study from the same group similarly found enlarged lateral ventricles in unaffected relatives from SCZ multiplex families, but preserved ventricular and hippocampal volumes in BD relatives, again arguing that some familial markers may be disorder-specific rather than fully shared ^55^.

Several limitations should be noted. The SAD and BD case-control samples, and all relative groups, are modest in size, limiting statistical power for subgroup analyses; weaker sex-map correlations in SAD and BD most plausibly reflect noisier maps rather than genuine biological divergence. The cross-sectional design cannot distinguish developmental stability from cohort effects or within-person change. The lack of intracranial volume or raw MRI is also important, because allometric adjustment materially affects morphometric inference and can explain apparent familial differences, particularly in BD-risk samples^43^. Medication, illness duration, comorbidities and chronicity were not modeled; residual effects on brain morphometry cannot therefore be excluded. The design could not separate genetic contribution from the shared environment.

In sum, charting the psychosis spectrum dimensionally and by familial risk - rather than by disorders - reveals a partly shared brain morphometry. A shared brain morphometry pattern, most strongly expressed in SCZ and most clearly carried by unaffected relatives in SA, spans SCZ, SAD and BD on a common population centile scale, while explicitly acknowledging that some familial and developmental signals remain diagnosis-specific in the broader literature. Normative modeling provides a principled, lifespan-referenced framework for identifying transdiagnostic and familial brain morphometry, with direct relevance for biomarker discovery and early intervention across the psychosis spectrum.

## Data availability

The clinical and imaging data used in this study were obtained from five multi-site datasets: BSNIP, Iowa Longitudinal Study, PARDIP, OpenNeuro ds000030, and MCIC. Data access is governed by each consortium’s institutional data-sharing agreements; researchers should contact the respective principal investigators. The BrainCharts population centile models are publicly available at https://github.com/brainchart/Lifespan.

## Code availability

Centile scores were generated using the publicly available GAMLSS-based BrainCharts population model^11,12^ at https://github.com/brainchart/Lifespan. Spatial null models used the ENIGMA toolbox^30^ (https://enigma-toolbox.readthedocs.io). All analysis code is available at https://github.com/NeuroimagingBrainNetworks/crossdiagnostic-relatives-psychosis.

## Competing interests

R.A.I.B. holds equity in and is a scientific advisor of Centile Bioscience. All other authors declare no known competing interests.

## Funding

R.R.G is funded by the Plan de Consolidación (CNS2023-143647), the ERANET Neuron JTC 2023 (ERP-2023-23684211) and the Plan de Generación de Conocimiento from the Agencia Estatal de Investigación (PID2025-167805OB-I00). Both R.R.G. and A.P. are funded by PID2021-122853OA-I00. J.S. is funded by the Psychosis Immune Mechanism Stratified Medicine Study (PIMS), UK Medical Research Council, MR/S037675/1. All research at the Department of Psychiatry in the University of Cambridge is supported by the NIHR Cambridge Biomedical Research Centre (NIHR203312) and the NIHR Applied Research Collaboration East of England. The views expressed are those of the author(s) and not necessarily those of the NIHR or the Department of Health and Social Care.

## Author contributions

A.P. performed data curation, methodological design, data analysis, and drafted the manuscript; C.G., P.S., N.G.S.M., C.A.M., P.S.Q., L.D., R.A.I.B., J.S., B.C.F. and R.R.G. contributed to data acquisition, provided advice on data analysis, and participated in writing and editing the manuscript. R.R.G. also contributed to conceptualization and supervision of the work. All authors approved the submitted version.

## Notes

### Author Declarations

Each primary study obtained ethical approval and informed consent when collecting data from the participants; the Ethical Research Committee of the University of Seville granted further approval (no. 2024-2534) for this secondary analysis.

