## Supplemental Material for "Shared normative brain morphometry across the psychosis spectrum and unaffected first-degree relatives"

### Supplementary Methods

#### Dataset description

**Bipolar-Schizophrenia Network on Intermediate Phenotypes (B-SNIP)**

The B-SNIP dataset is a large NIMH-funded multi-site consortium that collected clinical, neuroimaging, neurophysiological, and cognitive data from individuals with schizophrenia, schizoaffective disorder, bipolar disorder with psychosis, and healthy controls. Data were collected across six US sites (Hartford, Baltimore, Dallas, Boston, Detroit, and Chicago). For more information, see: <https://dx.doi.org/10.15154/tnzs-a323>

**Iowa Longitudinal Study (Iowa SCZ)**

The Iowa Longitudinal Study is a long-running investigation of schizophrenia-spectrum disorders conducted at the University of Iowa (Andreasen group). The dataset includes individuals with schizophrenia, schizoaffective disorder, and healthy controls, with predominantly male representation in the clinical sample. For more information, see: <https://dx.doi.org/10.15154/z32v-tv80>

**Psychosis and Affective Research Domains and Intermediate Phenotypes (PARDIP)**

The PARDIP study is a research initiative conducted at Yale University designed to study psychosis-spectrum and affective disorders and their intermediate phenotypes. The dataset consists of an adult cohort comprising individuals with bipolar disorder, schizophrenia, and schizoaffective disorder and matched healthy controls, spanning a broad age range. For more information, see: <https://dx.doi.org/10.15154/mn7v-nj79>

**OpenNeuro Dataset ds000030 (LA5c)**

The LA5c dataset is a phenome-wide investigation of neural and cognitive function, with participants recruited at UCLA. Participants include individuals with schizophrenia, bipolar disorder, and healthy controls. Imaging and phenotypic data are publicly available on OpenNeuro. For more information, see: <https://doi.org/10.18112/openneuro.ds000030.v1.0.0>

**Mind Clinical Imaging Consortium (MCIC)**

The MCIC dataset is a multi-site collection of structural MRI data acquired as part of a clinical investigation of schizophrenia. Participants were recruited across four US sites (Massachusetts General Hospital, University of New Mexico, University of Iowa, and Massachusetts Institute of Technology). The dataset includes individuals with schizophrenia and healthy controls. For more information, see: <https://doi.org/10.1007/s12021-013-9184-3>

#### Table S1. Participant demographics by study before QC

| **Study** | **Group** | **N** | **Median age** | **SD** | **Age range** |
| --- | --- | --- | --- | --- | --- |
| **MCIC** | CN Female | 62 | 30 | 12.2 | 18–58 |
|  | CN Male | 28 | 25.5 | 11.9 | 19–60 |
|  | SCZ Female | 78 | 30.5 | 10.8 | 18–57 |
|  | SCZ Male | 24 | 36.5 | 12.9 | 20–60 |
| **BSNIP** | CN Female | 122 | 37.2 | 12.9 | 9–63 |
|  | CN Male | 100 | 35 | 12.9 | 14.2–63.3 |
|  | SCZ Female | 88 | 40 | 12.8 | 10.7–62 |
|  | SCZ Male | 141 | 27.2 | 11.6 | 11–61 |
|  | SAD Female | 38 | 37.2 | 10.8 | 10.9–56.3 |
|  | SAD Male | 30 | 28.2 | 11.8 | 17.2–59.3 |
|  | BD Female | 76 | 40.1 | 12.8 | 18–64.3 |
|  | BD Male | 39 | 33 | 11.9 | 11–60.3 |
|  | SCZ-Relative Female | 150 | 46 | 15.5 | 10.9–65 |
|  | SCZ-Relative Male | 72 | 48.3 | 15.6 | 15–64.3 |
|  | SAD-Relative Female | 49 | 43.3 | 15.8 | 11.1–61.3 |
|  | SAD-Relative Male | 25 | 39.2 | 17.5 | 10.9–64.3 |
|  | BD-Relative Female | 74 | 49.1 | 16.8 | 10.9–65 |
|  | BD-Relative Male | 40 | 30.2 | 15.9 | 11–63 |
| **PARDIP** | CN Female | 29 | 13.8 | 4.8 | 7.5–23.7 |
|  | CN Male | 34 | 12.6 | 5.1 | 7.9–23.7 |
|  | BD Female | 60 | 17.9 | 4.3 | 7.1–23.3 |
|  | BD Male | 44 | 15 | 4.7 | 7.5–23.3 |
| **Iowa SCZ** | CN Female | 42 | 35.1 | 9.4 | 18.9–59 |
|  | CN Male | 65 | 25.9 | 7 | 17.3–46.6 |
|  | SCZ Female | 33 | 31 | 9.7 | 12.3–48.2 |
|  | SCZ Male | 67 | 24.2 | 9.1 | 16.3–49.8 |
|  | SAD Female | 3 | 28.8 | 16.3 | 25.2–55 |
|  | SAD Male | 6 | 30.1 | 8.2 | 15.6–35.5 |
| **LA5c** | CN Female | 57 | 27 | 8.6 | 21–50 |
|  | CN Male | 64 | 28.5 | 8.9 | 21–49 |
|  | SCZ Female | 11 | 38 | 8.9 | 26–49 |
|  | SCZ Male | 36 | 38 | 9.1 | 22–49 |
|  | BD Female | 21 | 35 | 8.9 | 22–50 |
|  | BD Male | 28 | 36.5 | 9.2 | 21–50 |

#### Table S2. Participant demographics by study (final sample)

| **Study** | **Group** | **N** | **Median age** | **SD** |
| --- | --- | --- | --- | --- |
| **MCIC** | CN Female | 51 | 31 | 10.7 |
|  | CN Male | 27 | 25 | 10.7 |
|  | SCZ Female | 74 | 30.5 | 10 |
|  | SCZ Male | 20 | 29.5 | 10 |
| **BSNIP** | CN Female | 87 | 35 | 9.3 |
|  | CN Male | 74 | 30.6 | 9.8 |
|  | SCZ Female | 64 | 36.1 | 9.5 |
|  | SCZ Male | 118 | 27.1 | 8.9 |
|  | SAD Female | 34 | 36.7 | 8.9 |
|  | SAD Male | 25 | 28.2 | 8.4 |
|  | BD Female | 61 | 35 | 10.3 |
|  | BD Male | 33 | 33 | 8.5 |
|  | SCZ-Relative Female | 76 | 38.1 | 10.7 |
|  | SCZ-Relative Male | 42 | 36.5 | 12.4 |
|  | SAD-Relative Female | 28 | 34.2 | 10.8 |
|  | SAD-Relative Male | 12 | 31.7 | 8.9 |
|  | BD-Relative Female | 28 | 39.2 | 10.5 |
|  | BD-Relative Male | 26 | 27.5 | 9.5 |
| **PARDIP** | CN Female | 9 | 19.7 | 2 |
|  | CN Male | 10 | 20.7 | 1.7 |
|  | BD Female | 30 | 20.5 | 1.5 |
|  | BD Male | 16 | 20.5 | 1.4 |
| **Iowa SCZ** | CN Female | 39 | 34.3 | 7.9 |
|  | CN Male | 63 | 26.7 | 6.8 |
|  | SCZ Female | 27 | 33.3 | 7.3 |
|  | SCZ Male | 65 | 25.2 | 9 |
|  | SAD Female | 2 | 27 | 2.6 |
|  | SAD Male | 5 | 31.2 | 6.6 |
| **LA5c** | CN Female | 57 | 27 | 8.6 |
|  | CN Male | 64 | 28.5 | 8.9 |
|  | SCZ Female | 11 | 38 | 8.9 |
|  | SCZ Male | 36 | 38 | 9.1 |
|  | BD Female | 21 | 35 | 8.9 |
|  | BD Male | 28 | 36.5 | 9.2 |

#### Table S3. Participant numbers by site (before QC)

|  | **MCIC** | | | **BSNIP** | | | | | | **PARDIP** | | | **Iowa SCZ** | **LA5c** | |
| --- | --- | --- | --- | --- | --- | --- | --- | --- | --- | --- | --- | --- | --- | --- | --- |
| **Group** | **A** | **C** | **D** | **Balt.** | **Bost.** | **Dallas** | **Det.** | **Hart.** | **Unk.** | **Bost.** | **Dallas** | **Hart.** | **Iowa City** | **35343** | **35426** |
| CN F | 35 | 14 | 13 | 35 | 8 | 14 | 9 | 7 | 2 | 8 | 14 | 7 | 42 | 46 | 11 |
| CN M | 9 | 10 | 9 | 23 | 13 | 5 | 13 | 16 | 6 | 13 | 5 | 16 | 65 | 54 | 10 |
| SCZ F | 34 | 21 | 23 | 26 | 9 | 31 | 7 | 15 |  | 9 | 31 | 15 | 33 | 7 | 4 |
| SCZ M | 10 | 6 | 8 | 59 | 14 | 30 | 2 | 36 |  | 14 | 30 | 36 | 67 | 16 | 20 |
| SAD F |  |  |  | 10 | 3 |  |  | 25 |  | 3 |  | 25 | 3 |  |  |
| SAD M |  |  |  | 10 | 1 |  |  | 19 |  | 1 |  | 19 | 6 |  |  |
| BD F |  |  |  | 20 | 8 | 21 | 6 | 31 |  | 8 | 21 | 31 |  | 14 | 7 |
| BD M |  |  |  | 9 | 9 | 14 |  | 21 |  | 9 | 14 | 21 |  | 12 | 16 |
| SCZ-Relative F |  |  |  | 41 | 14 | 44 | 6 | 45 |  |  |  |  |  |  |  |
| SCZ-Relative M |  |  |  | 23 | 6 | 19 | 3 | 21 |  |  |  |  |  |  |  |
| SAD-Relative F |  |  |  | 11 | 4 |  |  | 34 |  |  |  |  |  |  |  |
| SAD-Relative M |  |  |  | 9 | 1 |  |  | 15 |  |  |  |  |  |  |  |
| BD-Relative F |  |  |  | 29 | 9 | 9 | 3 | 24 |  |  |  |  |  |  |  |
| BD-Relative M |  |  |  | 11 | 5 | 6 |  | 18 |  |  |  |  |  |  |  |

#### Table S4. Participant numbers by site (final sample)

|  | **MCIC** | | | **BSNIP** | | | | | | **PARDIP** | | | **Iowa SCZ** | **LA5c** | |
| --- | --- | --- | --- | --- | --- | --- | --- | --- | --- | --- | --- | --- | --- | --- | --- |
| **Group** | **A** | **C** | **D** | **Balt.** | **Bost.** | **Dallas** | **Det.** | **Hart.** | **Unk.** | **Bost.** | **Dallas** | **Hart.** | **Iowa City** | **35343** | **35426** |
| CN F | 26 | 12 | 13 | 18 | 10 | 6 | 8 | 3 | 2 | 10 | 6 | 3 | 39 | 46 | 11 |
| CN M | 9 | 9 | 9 | 16 | 2 | 19 | 12 | 8 | 4 | 2 | 19 | 8 | 63 | 54 | 10 |
| SCZ F | 31 | 20 | 23 | 18 | 8 | 23 | 4 | 11 |  | 8 | 23 | 11 | 27 | 7 | 4 |
| SCZ M | 8 | 5 | 7 | 47 | 13 | 24 | 2 | 32 |  | 13 | 24 | 32 | 65 | 16 | 20 |
| SAD F |  |  |  | 9 | 3 |  |  | 22 |  | 3 |  | 22 | 2 |  |  |
| SAD M |  |  |  | 9 | 1 |  |  | 15 |  | 1 |  | 15 | 5 |  |  |
| BD F |  |  |  | 16 | 2 | 14 | 3 | 14 |  | 2 | 14 | 14 |  | 14 | 7 |
| BD M |  |  |  | 6 | 2 | 8 |  | 6 |  | 2 | 8 | 6 |  | 12 | 16 |
| SCZ-Relative F |  |  |  | 22 | 7 | 21 | 3 | 23 |  |  |  |  |  |  |  |
| SCZ-Relative M |  |  |  | 16 | 4 | 12 | 2 | 8 |  |  |  |  |  |  |  |
| SAD-Relative F |  |  |  | 5 | 2 |  |  | 21 |  |  |  |  |  |  |  |
| SAD-Relative M |  |  |  | 5 | 1 |  |  | 6 |  |  |  |  |  |  |  |
| BD-Relative F |  |  |  | 11 | 4 | 2 | 1 | 10 |  |  |  |  |  |  |  |
| BD-Relative M |  |  |  | 6 | 3 | 4 |  | 13 |  |  |  |  |  |  |  |

#### Table S5. Final sample group differences for age and sex

| **Group** | **N** | **% Female** | **χ²(sex)** | **p(sex)** | **Wt. median age** | **SD** | **t (age vs CN)** | **p(age)** |
| --- | --- | --- | --- | --- | --- | --- | --- | --- |
| **CN** | 487 | 50.3% | — | — | 29.8 | 8.7 | — | — |
| **SCZ** | 415 | 42.4% | 5.62 | 0.018 | 30.6 | 9.2 | 1.50 | 0.134 |
| **SAD** | 66 | 54.5% | 0.42 | 0.518 | 32.8 | 8.3 | 0.91 | 0.363 |
| **BD** | 189 | 59.3% | 4.38 | 0.036 | 31.3 | 7.5 | -0.55 | 0.580 |
| **SCZ-Relative** | 118 | 64.4% | 7.58 | 0.006 | 37.5 | 11.3 | 3.48 | 0.001 |
| **SAD-Relative** | 40 | 70.0% | 5.74 | 0.017 | 33.5 | 10.2 | 1.46 | 0.151 |
| **BD-Relative** | 54 | 51.9% | 0.05 | 0.830 | 33.6 | 10.0 | 1.10 | 0.274 |

#### Table S6. Regions included in the analyses

| Region name | Type | Measure |
| --- | --- | --- |
| Banks of the Superior Temporal Sulcus | Cortical | CT, GMV, SA |
| Caudal Anterior Cingulate Cortex | Cortical | CT, GMV, SA |
| Caudal Middle Frontal Gyrus | Cortical | CT, GMV, SA |
| Cuneus | Cortical | CT, GMV, SA |
| Entorhinal Cortex | Cortical | CT, GMV, SA |
| Frontal Pole | Cortical | CT, GMV, SA |
| Fusiform Gyrus | Cortical | CT, GMV, SA |
| Inferior Parietal Lobule | Cortical | CT, GMV, SA |
| Inferior Temporal Gyrus | Cortical | CT, GMV, SA |
| Insula | Cortical | CT, GMV, SA |
| Isthmus of the Cingulate Cortex | Cortical | CT, GMV, SA |
| Lateral Occipital Cortex | Cortical | CT, GMV, SA |
| Lateral Orbitofrontal Cortex | Cortical | CT, GMV, SA |
| Lingual Gyrus | Cortical | CT, GMV, SA |
| Medial Orbitofrontal Cortex | Cortical | CT, GMV, SA |
| Middle Temporal Gyrus | Cortical | CT, GMV, SA |
| Paracentral Lobule | Cortical | CT, GMV, SA |
| Parahippocampal Gyrus | Cortical | CT, GMV, SA |
| Pars Opercularis | Cortical | CT, GMV, SA |
| Pars Orbitalis | Cortical | CT, GMV, SA |
| Pars Triangularis | Cortical | CT, GMV, SA |
| Pericalcarine Cortex | Cortical | CT, GMV, SA |
| Postcentral Gyrus | Cortical | CT, GMV, SA |
| Posterior Cingulate Cortex | Cortical | CT, GMV, SA |
| Precentral Gyrus | Cortical | CT, GMV, SA |
| Precuneus | Cortical | CT, GMV, SA |
| Rostral Anterior Cingulate Cortex | Cortical | CT, GMV, SA |
| Rostral Middle Frontal Gyrus | Cortical | CT, GMV, SA |
| Superior Frontal Gyrus | Cortical | CT, GMV, SA |
| Superior Parietal Lobule | Cortical | CT, GMV, SA |
| Superior Temporal Gyrus | Cortical | CT, GMV, SA |
| Supramarginal Gyrus | Cortical | CT, GMV, SA |
| Temporal Pole | Cortical | CT, GMV, SA |
| Transverse Temporal Gyrus (Heschl's Gyrus) | Cortical | CT, GMV, SA |
| Nucleus Accumbens | Subcortical | GMV |
| Amygdala | Subcortical | GMV |
| Caudate Nucleus | Subcortical | GMV |
| Hippocampus | Subcortical | GMV |
| Pallidum (Globus Pallidus) | Subcortical | GMV |
| Putamen | Subcortical | GMV |
| Thalamus | Subcortical | GMV |

### Supplementary Figures

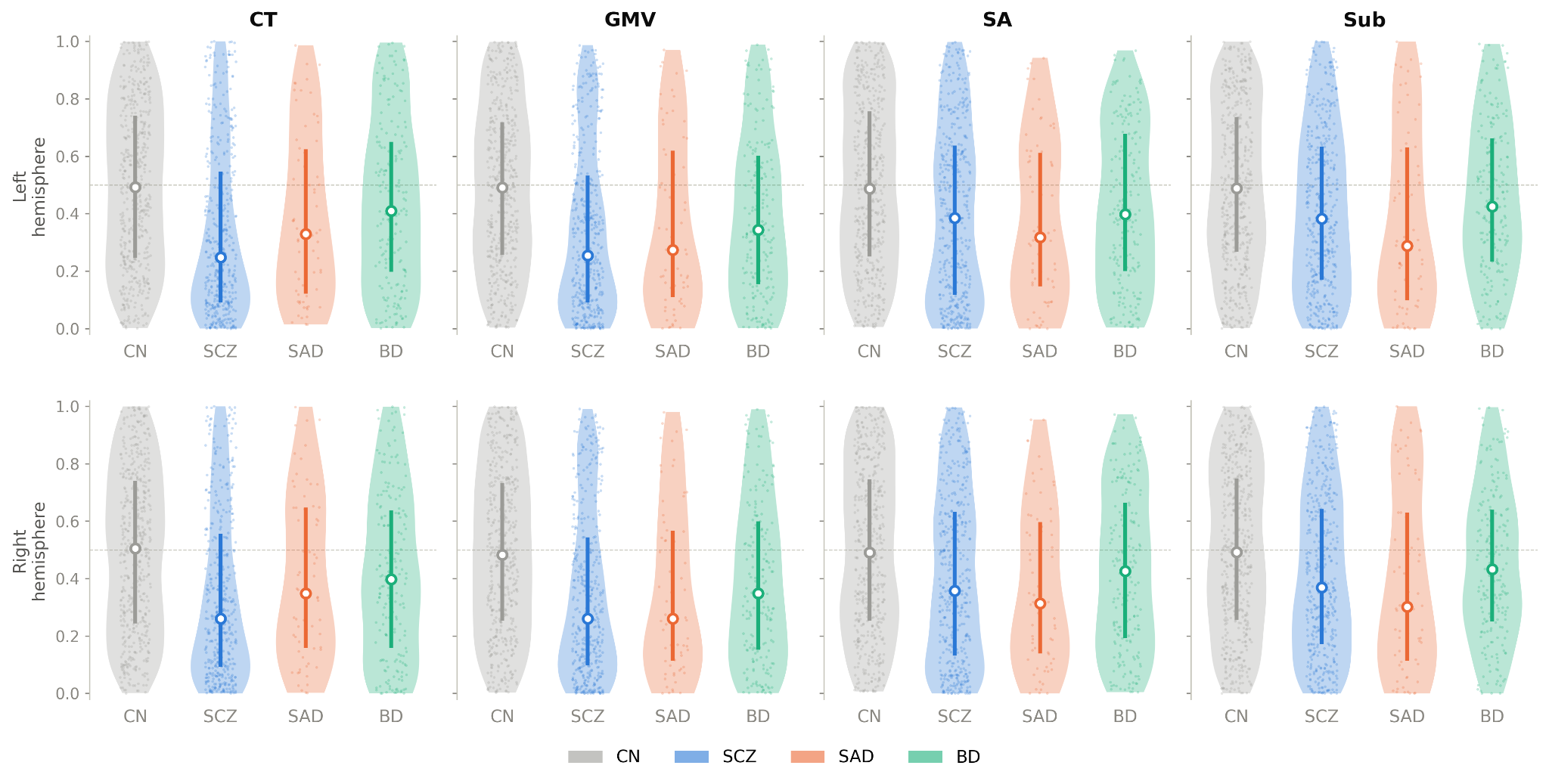

**Supplementary Figure S1.** Violin plots show the distribution of normative centile scores separately for the left (top row) and right (bottom row) hemispheres across four morphometric measures. Each violin is overlaid with individual data points; the circle and vertical bar indicate the median and interquartile range, respectively. Groups are displayed for healthy controls (CN), schizophrenia (SCZ), schizoaffective disorder (SAD), and bipolar disorder (BD). Centile scores were derived from a normative model estimated in a large healthy reference sample; values below 0.5 indicate below-median brain morphometry relative to the reference population.

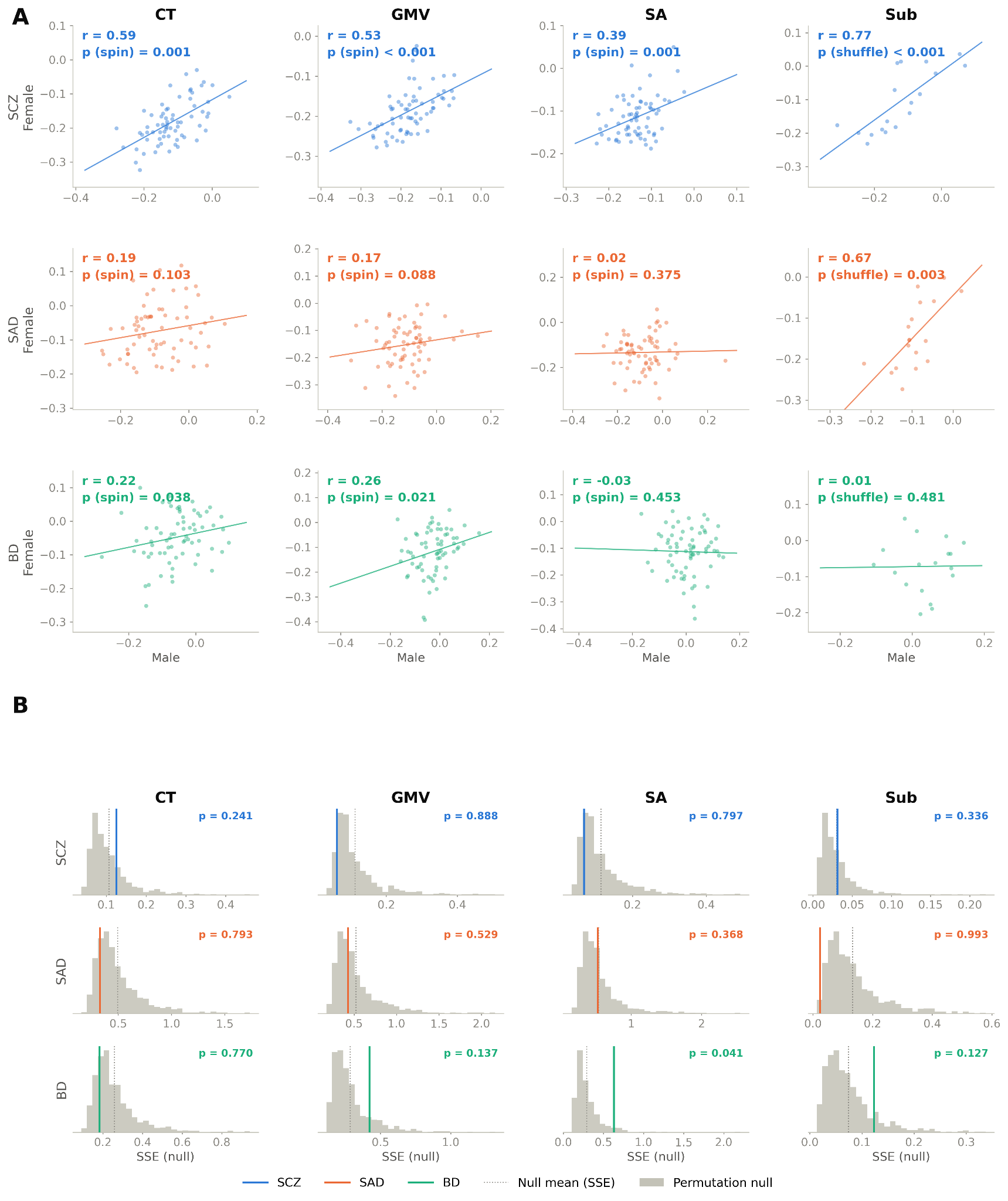

**Supplementary Figure S2.** (A) Correlation of sex-stratified brain maps for each condition and brain measure. Each point represents one region. The solid line is the least-squares fit. (B) Permutation null distributions for the male–female map correlation. For each condition-by-measure combination, sex labels were shuffled, and the SSE of the female and male maps was recomputed. The solid vertical line marks the observed *SSE*; the dotted vertical line marks the mean of the permuted distribution. No permutation was significant after FDR correction.

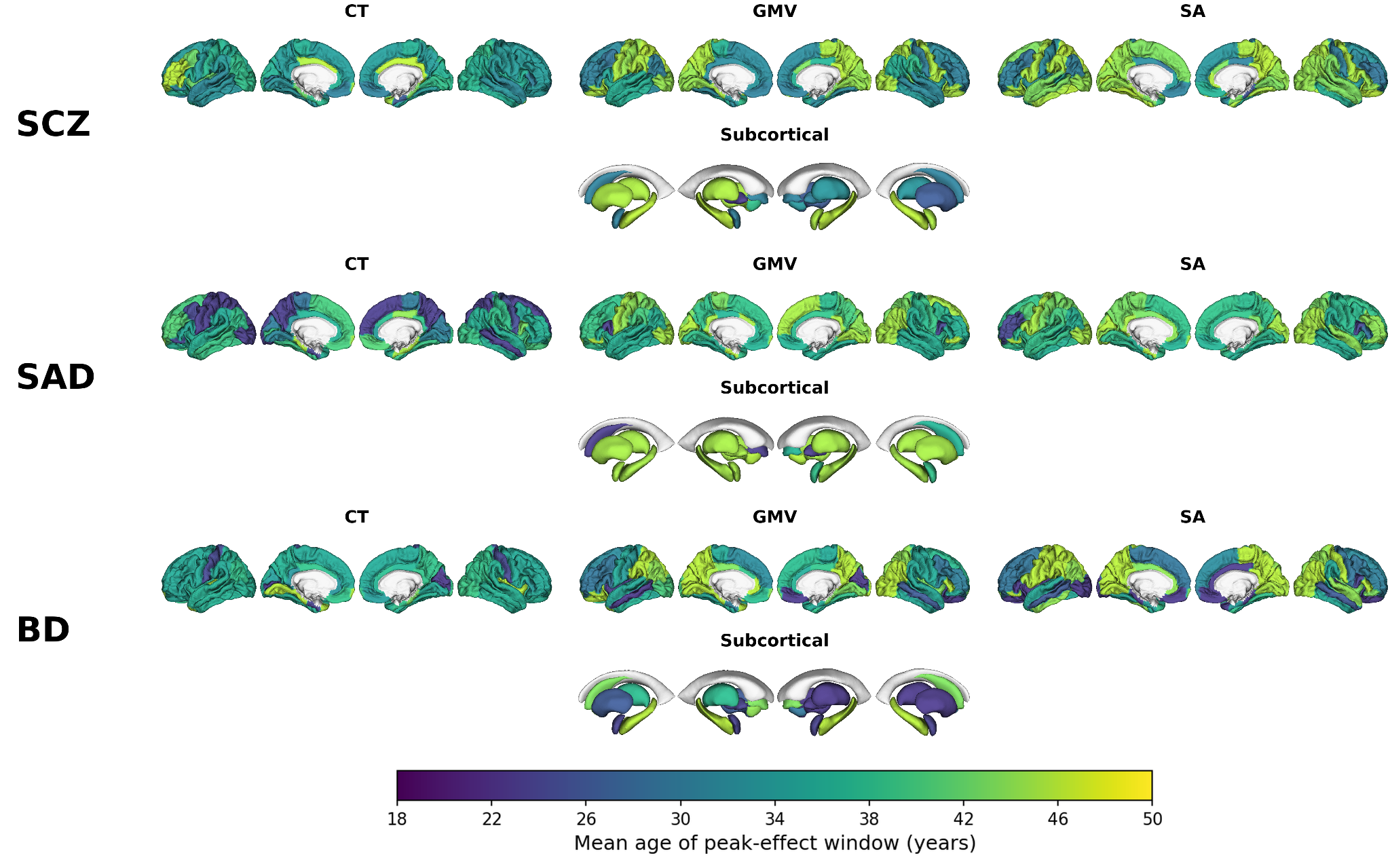

**Supplementary Figure S3.** Cortical surface and subcortical volume maps display the peak Cohen's *d* effect size, reflecting the epoch of greatest case–control difference, per region for SCZ, SAD, and BD across four morphometric measures. Color encodes the sliding-window mean age. No permutation-based significance threshold was applied.

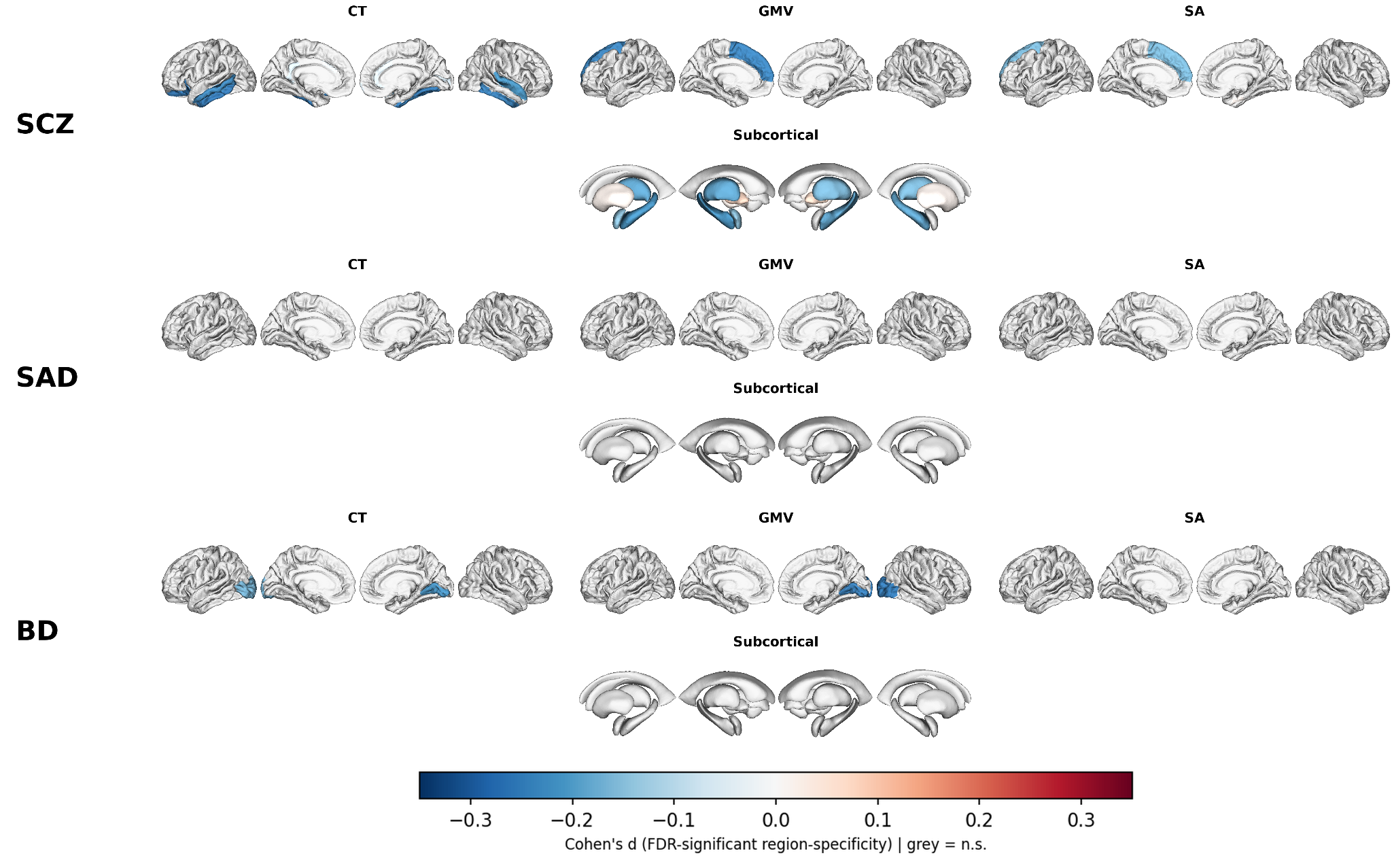

**Supplementary Figure S4.** Case–control differences in cortical and subcortical centile scores for SCZ (top), SAD (middle), and BD (bottom), each versus controls after re-expressing centiles as the difference between the regional value and the hemispheric mean. Significant regions after FDR are colored by their corrected case-versus-control *d*; the remaining regions are colored in gray.

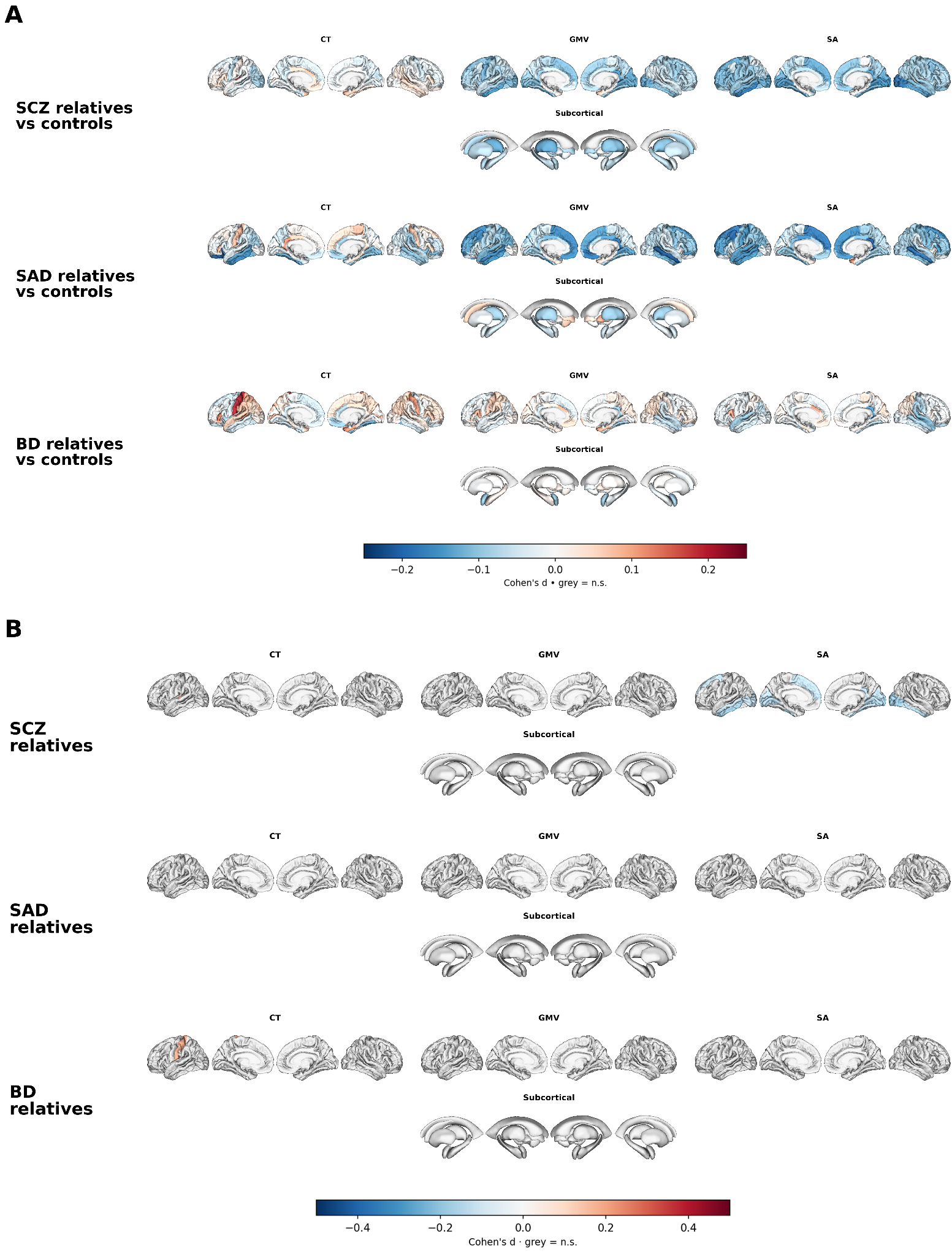

**Supplementary Figure S5.** Unthresholded (panel A) and after FDR correction (panel B) relative-versus-control Cohen's d maps per diagnosis (rows) and measure (columns).
